# A Fully Decentralized, Randomized, Double-Blind, Placebo-Controlled Trial of Three Multi-Botanical Supplement Formulations for Pain

**DOI:** 10.64898/2026.11.20.26368589

**Authors:** Kaitlyn P. White, Jaime L. Tartar, Macarena Roel, Jeff Chen, Susan Hewlings

## Abstract

**Introduction:** Multi-botanical dietary supplements are widely used for chronic pain, but rigorous comparative evidence is limited.

**Objectives:** To evaluate three multi-ingredient botanical formulations for pain, anxiety, sleep, and mood.

**Methods:** In this decentralized, randomized, double-blind, placebo-controlled trial, US adults aged ≥21 years were stratified by sex and baseline pain and randomized 1:1:1:1 to placebo or one of three active formulations for 6 weeks. The primary outcome was a composite pain score derived from pain interference, neuropathic pain, nociceptive pain, and pain-intensity; secondary outcomes were anxiety, sleep disturbance, and mood. Primary and secondary outcomes were analyzed with longitudinal mixed-effects models.

**Results:** The modified intent-to-treat cohort included 795 participants. The primary and secondary analyses did not demonstrate statistically significant differences between any active formulation and placebo. In exploratory analyses, participants receiving RLN98 were more likely than placebo recipients to achieve a minimum clinically important difference in pain-intensity (73.2% vs 58.1%; risk ratio 1.26, 95% confidence interval 1.02–1.56; *p* = 0.03). Exploratory moderation analyses also suggested potential age-related differences in treatment response, particularly for neuropathic pain. The formulations were well tolerated, with predominantly mild gastrointestinal side effects reported.

**Conclusion:** None of the formulations outperformed placebo on prespecified outcomes. The observed RLN98 pain-intensity and age-related findings require confirmation in future trials.

**Summary:** Three multi-botanical supplement formulations did not outperform placebo for pain in a decentralized randomized trial; exploratory pain-intensity responder and age-related signals warrant confirmation.

## 1. Introduction

Chronic pain affects a substantial proportion of adults and is a leading driver of disability and health-care use [17]. Dissatisfaction with conventional analgesics and concern about opioids have fueled consumer use of multi-ingredient botanical supplements [15]. Individual constituents—including turmeric/curcumin, Boswellia serrata, and Harpagophytum procumbens (devil’s claw)—have shown modest analgesic signals, particularly in osteoarthritis and, for devil’s claw, low back pain [4,5,18]. However, efficacy findings for individual ingredients do not establish the effectiveness of fixed multi-ingredient products, which often combine numerous constituents at different doses.

Common ingredients in these products have complementary anti-inflammatory and antioxidant actions: curcumin modulates NF-κB signaling [1], boswellic acids and ginger affect lipoxygenase/cyclooxygenase pathways [2,7], devil’s claw contains anti-inflammatory iridoid glycosides [11], and alpha-lipoic acid and rutin have antioxidant activity relevant to inflammatory and neuropathic pain [6,10]. Yucca root and proteolytic enzyme blends are also frequently included in multi-ingredient supplements. Because chronic pain can involve multiple inflammatory and oxidative pathways, combining agents with distinct mechanisms is biologically plausible [13], but placebo-controlled evidence evaluating fixed-dose combination supplements remains limited.

This evidence gap is particularly important in pain research, where placebo responses can be substantial [16]. Decentralized, direct-to-consumer trials offer a pragmatic way to generate placebo-controlled evidence under real-world use conditions [8]. We therefore conducted a decentralized randomized controlled trial comparing three multi-botanical formulations with placebo over six weeks, evaluating pain, anxiety, sleep, and mood.

## 2. Methods

### 2.1. Design and participants

This randomized, double-blind, placebo-controlled, parallel-group trial was conducted virtually and reported in accordance with CONSORT guidance [14]. The study protocol (RADX_P_2403_RLN) was approved by the Sterling Institutional Review Board (14361-SHewlings) and pre-registered (ClinicalTrials.gov NCT07160712). Participants were recruited between September 4 and September 27, 2025. Eligible participants were adults aged 21 years and older who demonstrated potential for at least 30% improvement in their screener pain score (PEG) [9]; 97% reported pain lasting three months or longer. All participants provided informed consent electronically.

### 2.2. Randomization, blinding, and interventions

Participants were stratified by sex and baseline pain score and randomized to one of four arms: RLN95, RLN97, RLN98, or matching placebo (LivingWell Nutraceuticals, Austin, TX, USA). Participants were blinded to assignment. Study product was shipped to participants’ homes. All arms consisted of three capsules taken twice daily on an empty stomach, 30 minutes before or after meals, for six weeks. The three active formulations shared a common botanical base (devil’s claw, rutin, turmeric, orange bioflavonoids, yucca root, and a proprietary enzyme blend) and differing doses of alpha-lipoic acid, ginger, and Boswellia serrata (see Table 1). RLN97 and RLN98 shared identical ingredients and doses (per 3-capsule serving: alpha-lipoic acid 27 mg, ginger extract 30 mg, and *Boswellia serrata* extract 100 mg, compared with 51 mg, 90 mg, and 150 mg, respectively, in RLN95), but RLN98 was formulated as a delayed-release capsule.

**Table 1.** Composition and dosing regimen of the study formulations, by treatment arm.

| **Ingredient** | **RLN95** | **RLN97** | **RLN98** | **Placebo** |
|---|---|---|---|---|
| Devil’s claw extract | 30 mg | 30 mg | 30 mg | — |
| Rutin | 30 mg | 30 mg | 30 mg | — |
| Alpha-lipoic acid | 51 mg | 27 mg | 27 mg | — |
| Turmeric | 60 mg | 60 mg | 60 mg | — |
| Ginger extract | 90 mg | 30 mg | 30 mg | — |
| Orange bioflavonoids | 90 mg | 90 mg | 90 mg | — |
| Yucca root | 90 mg | 90 mg | 90 mg | — |
| Boswellia serrata extract | 150 mg | 100 mg | 100 mg | — |
| HNS enzyme blend | 750 mg | 750 mg | 750 mg | — |
| **Total per 3-capsule serving (approx.)** | **1,341 mg** | **1,207 mg** | **1,207 mg** | **Inert / matching** |
| **Dosing regimen** |  |  |  |  |
| **Regimen** | **Timing** | **Duration** |  |  |
| 3 capsules, twice daily (6 capsules/day) — all arms | On an empty stomach, 30 min before or after meals | 6-week intervention period |  |  |

*Note: RLN97 and RLN98 share the same listed ingredients and doses; RLN98 is formulated as a delayed-release capsule. Placebo capsules were visually matched and contained no active ingredients.*

### 2.3. Outcomes

The prespecified primary outcome was a composite pain score derived from four validated PROMIS pain domains: Pain Interference 6A, Neuropathic Pain Quality 5A, Nociceptive Pain Quality 5A, and Pain Intensity 1A [3]. In primary analyses, the composite was modeled as a single score. Because the PROMIS pain instruments are validated as domain-specific measures rather than as a single overall-health construct, the composite was also decomposed into these four component measures. Secondary outcomes were feelings of anxiety (PROMIS Anxiety 4A), sleep disturbance (PROMIS Sleep Disturbance 4A), and mood (PROMIS Depression 4A), each with higher scores indicating worse status [3]. Outcomes were assessed at baseline and weekly during the six-week intervention via validated self-report instruments completed on participants’ mobile device or computer. Measures and scoring are summarized in Table 2.

**Table 2.** Primary and secondary outcome measures.

| **Outcome (measure)** | **Description** | **Scoring** |
|---|---|---|
| Pain composite (primary) | Composite of PROMIS Pain Interference 6A, Neuropathic Pain 5A, Nociceptive Pain 5A, and Pain Intensity 1A | Higher = greater overall pain |
| Anxiety | PROMIS Anxiety 4A | Higher = greater anxiety |
| Sleep disturbance | PROMIS Sleep Disturbance 4A | Higher = greater disturbance |
| Mood | PROMIS Depression 4A | Higher = worse mood |

### 2.4. Statistical analysis

Analyses followed a modified intent-to-treat (mITT) approach, including all randomized participants who received study product and completed at least one post-baseline assessment, analyzed according to the assigned arm. A Monte Carlo power analysis was conducted to detect a small effect size (i.e. Cohen’s d = 0.2) with 80% power, accounting for anticipated attrition. The primary analysis used longitudinal mixed-effects models testing the arm-by-time interaction, adjusted for baseline value, baseline-by-time interaction, age, sex, and BMI, with participant-level random intercepts and time slopes. Responder analyses evaluated achievement of a prespecified minimum clinically important difference (MCID; ≥0.5 baseline SD [12]) using Poisson generalized linear models with robust variance to estimate risk ratios (RRs). Exploratory component analyses applied the same models to each of the four PROMIS pain domains and were interpreted as hypothesis-generating due to multiple comparisons.

## 3. Results

### 3.1. Participants, engagement, and adherence

Of 3,449 individuals screened, 1,000 were randomized (Fig. 1). The mITT population included 795 participants (79.5%): placebo (*n* = 192), RLN95 (*n* = 207), RLN97 (*n* = 195), and RLN98 (*n* = 201). Participants had a mean (± SD) age of 53.9 ± 11.4 years, 60.3% were female, and 97.0% reported pain lasting ≥3 months. Weekly survey completion ranged from 66.2% to 89.6%, and adherence was high across arms, averaging 5.1–5.5 capsules/day over 6.2–6.7 days/week.

**Figure 1.**
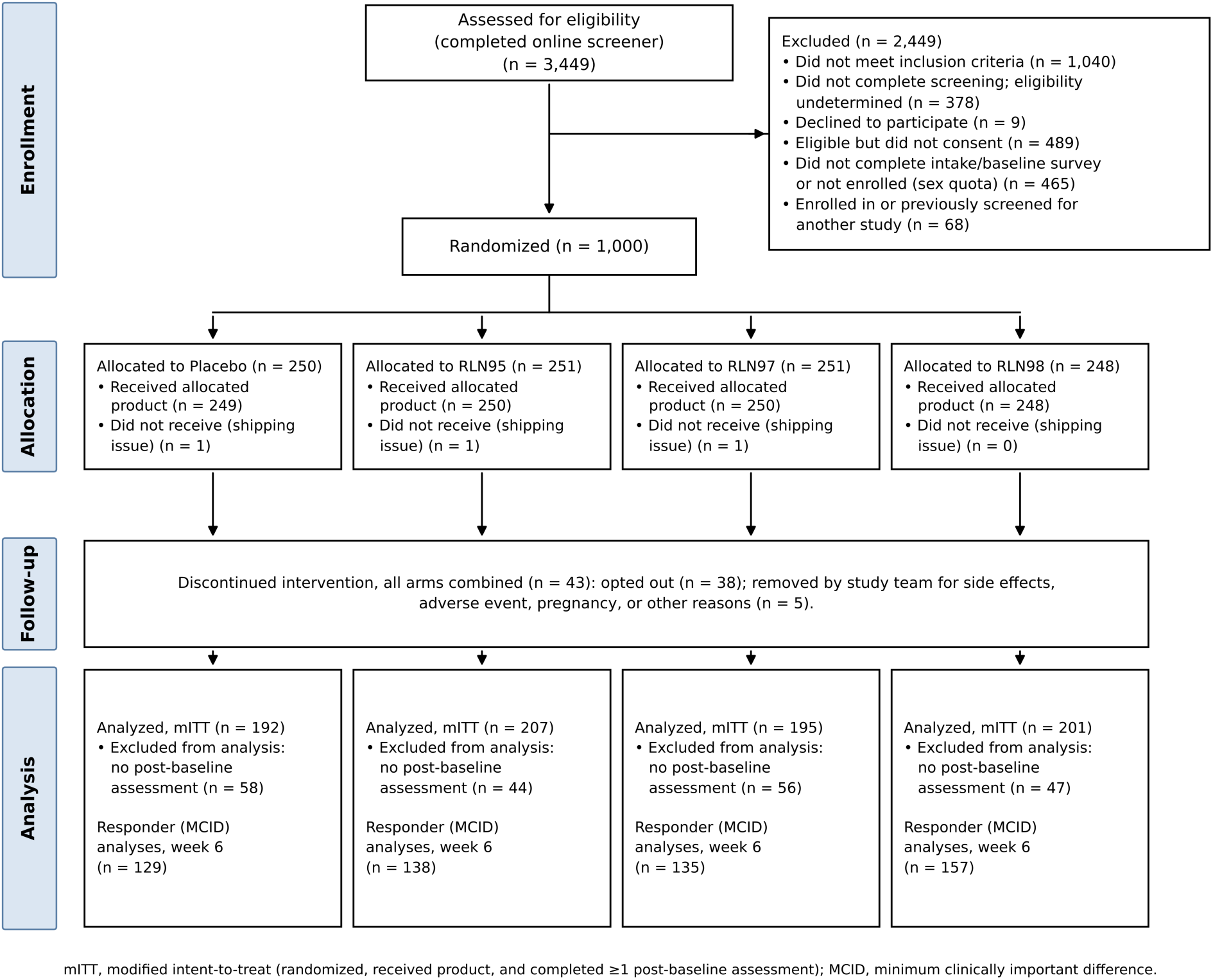
CONSORT flow diagram of participant screening, randomization, allocation, follow-up, and analysis.

### 3.2. Primary and secondary outcomes

Pain composite scores, feelings of anxiety, sleep disturbance, and mood improved over the six weeks in all arms, including placebo. There was no statistically significant arm-by-time interaction for the primary or secondary outcomes (see Table 3). Responder analyses showed no significant between-arm differences in the likelihood of achieving an MCID for the primary or any secondary outcome (see Table 4).

**Table 3.** Arm-by-time interaction for the primary and secondary outcomes (mITT cohort, N = 795).

| **Outcome** | **Arm×time interaction (omnibus χ<sup>2</sup>(3), p)** | **RLN95 vs Placebo Δ (95% CI), p** | **RLN97 vs Placebo Δ (95% CI), p** | **RLN98 vs Placebo Δ (95% CI), p** |
|---|---|---|---|---|
| **Pain composite (primary)** | 1.20, p = .754 (NS) | 0.00 (−0.03, 0.03), p = .952 | −0.00 (−0.03, 0.02), p = .755 | 0.01 (−0.02, 0.04), p = .495 |
| Anxiety | 4.53, p = .210 (NS) | −0.03 (−0.14, 0.07), p = .544 | 0.08 (−0.03, 0.19), p = .150 | 0.02 (−0.08, 0.13), p = .641 |
| Sleep disturbance | 1.02, p = .796 (NS) | −0.05 (−0.17, 0.07), p = .459 | −0.03 (−0.15, 0.10), p = .692 | 0.01 (−0.10, 0.12), p = .865 |
| Mood (depression) | 0.52, p = .915 (NS) | −0.00 (−0.10, 0.10), p = .996 | −0.00 (−0.09, 0.09), p = .945 | 0.03 (−0.07, 0.12), p = .578 |

*NS = not statistically significant. Δ = model-based contrast (active arm minus placebo) in predicted marginal slope (rate of change per study week) from a longitudinal mixed-effects model with fixed effects for arm, time, arm×time, baseline value, baseline×time, age, sex, and BMI, a participant-level random intercept, and a random slope for time. CI = confidence interval. Omnibus test is the overall arm×time interaction (3 df) for each outcome. Values are rounded to two decimals; 0.00 and −0.00 denote nonzero estimates smaller than ±0.005.*

**Table 4.**
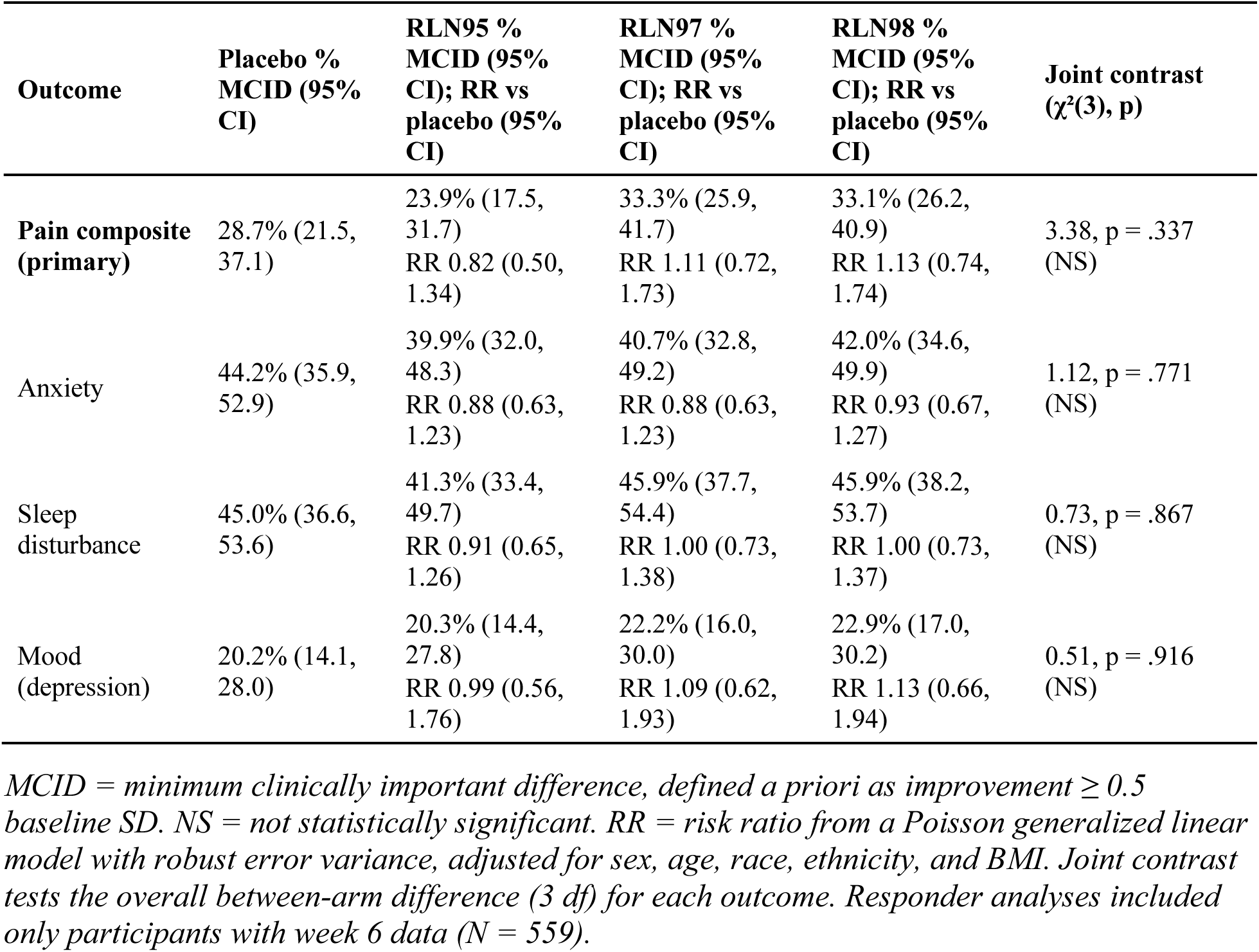
Responder (MCID) analysis for the primary and secondary outcomes (mITT cohort responder models, N = 559).

### 3.3. Exploratory component-level analyses

Domain-level analyses identified a treatment signal for RLN98 despite the null primary composite result (Tables 5 and 6). Participants receiving RLN98 were 26% more likely than placebo recipients to achieve an MCID in pain-intensity (73.2% vs. 58.1%; RR 1.26, 95% CI 1.02–1.56; *p* = .03). No significant arm-by-time interactions were detected for the individual pain domains, and the remaining responder comparisons were not statistically significant.

**Table 5.** Arm-by-time interaction (rate of change) for the four PROMIS components of the primary pain composite (mITT cohort, N = 795).

| **PROMIS component** | **Arm×time interaction (omnibus χ<sup>2</sup>(3), p)** | **RLN95 vs Placebo Δ (95% CI), p** | **RLN97 vs Placebo Δ (95% CI), p** | **RLN98 vs Placebo Δ (95% CI), p** |
|---|---|---|---|---|
| **Pain Intensity 1A** | 2.06, p = .561 (NS) | −0.01 (−0.09, 0.07), p = .858 | −0.05 (−0.13, 0.03), p = .202 | −0.01 (−0.08, 0.07), p = .834 |
| Neuropathic Pain Quality 5A | 5.34, p = .148 (NS) | −0.01 (−0.15, 0.14), p = .936 | 0.09 (−0.08, 0.25), p = .309 | 0.13 (−0.02, 0.28), p = .093 |
| Nociceptive Pain Quality 5A | 2.31, p = .511 (NS) | −0.08 (−0.27, 0.10), p = .385 | −0.13 (−0.32, 0.06), p = .179 | −0.02 (−0.20, 0.16), p = .828 |
| Pain Interference 6A | 0.80, p = .849 (NS) | 0.10 (−0.13, 0.33), p = .388 | 0.05 (−0.19, 0.29), p = .706 | 0.04 (−0.18, 0.26), p = .722 |

*NS = not statistically significant. Δ = model-based contrast (active arm minus placebo) in predicted marginal slope (rate of change per study week) from a longitudinal mixed-effects model with fixed effects for arm, time, arm×time, baseline value, baseline×time, age, sex, and BMI, a participant-level random intercept, and a random slope for time. CI = confidence interval. Omnibus test is the overall arm×time interaction (3 df) for each outcome.*

**Table 6.** Responder (MCID) analysis for the four PROMIS components of the primary pain composite (mITT cohort responder models, N = 559).

| **PROMIS component** | **Placebo % MCID (95% CI)** | **RLN95 % MCID (95% CI); RR (95% CI), p** | **RLN97 % MCID (95% CI); RR (95% CI), p** | **RLN98 % MCID (95% CI); RR (95% CI), p** |
|---|---|---|---|---|
| **Pain Intensity 1A** | 58.1% (49.4, 66.4) | 66.7% (58.4, 74.0)<br>RR 1.14 (0.91, 1.44), p = .487 | 63.7% (55.3, 71.4)<br>RR 1.09 (0.86, 1.38), p = 1.000 | 73.2% (65.8, 79.6)<br>**RR 1.26 (1.02, 1.56), p = .030** |
| Neuropathic Pain Quality 5A | 45.0% (36.6, 53.6) | 39.1% (31.3, 47.5)<br>RR 0.87 (0.61, 1.23), p = .975 | 43.0% (34.9, 51.5)<br>RR 0.95 (0.68, 1.32), p = 1.000 | 43.3% (35.8, 51.2)<br>RR 0.97 (0.70, 1.33), p = 1.000 |
| Nociceptive Pain Quality 5A | 55.8% (47.1, 64.1) | 64.5% (56.2, 72.0)<br>RR 1.15 (0.90, 1.45), p = .524 | 53.3% (44.9, 61.6)<br>RR 0.93 (0.71, 1.22), p = 1.000 | 64.3% (56.5, 71.4)<br>RR 1.14 (0.90, 1.44), p = .557 |
| Pain Interference 6A | 58.9% (50.2, 67.1) | 52.9% (44.5, 61.1)<br>RR 0.89 (0.69, 1.15), p = .864 | 55.6% (47.1, 63.7)<br>RR 0.92 (0.71, 1.19), p = 1.000 | 61.8% (53.9, 69.1)<br>RR 1.03 (0.82, 1.30), p = 1.000 |

*MCID = minimum clinically important difference, defined a priori as improvement ≥ 0.5 baseline SD. RR = risk ratio from a Poisson generalized linear model with robust error variance, adjusted for sex, age, race, ethnicity, and BMI.  Responder analyses included only participants with week 6 data (N = 559).*

Exploratory analyses examined whether treatment effects varied by age (Table 7). For the overall pain composite, younger participants receiving RLN97 demonstrated greater improvement relative to placebo (*p* = .039), although the overall arm-by-time-by-age interaction was not significant (χ²(3) = 4.71, *p* = .194). A significant arm-by-time-by-age interaction was observed for neuropathic pain (χ²(3) = 10.55, *p* = .014), with greater age-dependent improvement relative to placebo for both RLN97 (*p* = .002) and RLN98 (*p* = .013). For pain-intensity, the age-dependent contrast was also significant for RLN97 (*p* = .033), despite a nonsignificant overall interaction (χ²(3) = 5.12, *p* = .163). No significant age-related effects were detected for nociceptive pain (χ²(3) = 3.03, *p* = .388) or pain interference (χ²(3) = 0.84, *p* = .839).

**Table 7.** Exploratory age-related effect modification (study arm × study week × age) for the four PROMIS pain domains (mITT cohort, N = 795).

| **PROMIS component** | **Arm×time×age interaction (omnibus χ<sup>2</sup>(3), p)** | **RLN95: 3-way coef. (95% CI), p** | **RLN97: 3-way coef. (95% CI), p** | **RLN98: 3-way coef. (95% CI), p** |
|---|---|---|---|---|
| Pain Composite Score | 4.71, p = .194 (NS) | 0.00 (−0.00, 0.00), p = .140 | **0.00 (−0.00, 0.01), p = .039** | 0.00 (−0.00, 0.00), p = .117 |
| Pain Intensity | 5.12, p = .163 (NS) | 0.01 (−0.00, 0.01), p = .176 | **0.01 (0.00, 0.02), p = .033** | 0.01 (−0.00, 0.01), p = .095 |
| Neuropathic Pain Quality 5A | 10.55, p = .014 | 0.01 (−0.00, 0.02), p = .063 | **0.02 (0.01, 0.03), p = .002** | **0.02 (0.00, 0.03), p = .013** |
| Nociceptive Pain Quality 5A | 3.03, p = .388 (NS) | 0.01 (−0.01, 0.03), p = .295 | 0.01 (−0.00, 0.03), p = .129 | 0.01 (−0.00, 0.03), p = .146 |
| Pain Interference 6A | 0.84, p = .839 (NS) | 0.00 (−0.02, 0.02), p = .735 | −0.00 (−0.03, 0.02), p = .644 | −0.00 (−0.02, 0.02), p = .719 |

***NS** = not statistically significant. **Coefficient** = study arm × week × age interaction from a mixed-effects linear regression adjusted for sex, BMI, baseline value, baseline × week, and age interaction terms. Positive coefficients indicate greater improvement versus placebo among younger participants (i.e., relative benefit decreases with age). **Bold** indicates p < .05. These exploratory analyses were not prespecified. Values are rounded to two decimals; 0.00 and −0.00 denote nonzero estimates smaller than ±0.005.*

### 3.4. Side Effect Profile

Participants receiving RLN95 (23.7%), RLN97 (20.0%), and RLN98 (20.4%) reported higher rates of side effects than placebo (13.0%); however, the overall between-arm difference was not statistically significant (p > .05). Side effects were largely mild and gastrointestinal, and none were classified as serious or required emergency health-care services.

## 4. Discussion

In this decentralized, randomized, double-blind, placebo-controlled trial, all study arms improved over six weeks. The three multi-botanical formulations did not differ from placebo on the prespecified pain composite or secondary outcomes of anxiety, sleep, and mood. All formulations were well tolerated, with predominantly mild gastrointestinal side effects, no serious adverse events, and no significant between-arm differences in side effect frequency. The improvement observed in all arms, including placebo, is consistent with patterns reported in previous pain trials [16] and underscores the difficulty of distinguishing treatment effects from nonspecific improvement.

Two findings from the exploratory analyses merit further investigation. First, a greater proportion of participants receiving RLN98 achieved a minimum clinically important difference in pain-intensity compared with placebo, despite the absence of a significant difference in mean pain-intensity change over time. This divergence suggests that any potential signal may be better reflected in the proportion of participants achieving clinically meaningful improvement than in average change. Notably, RLN97 and RLN98 contained the same listed ingredients and doses, both lower than RLN95, but RLN98 used a delayed-release capsule, raising a testable—though unproven—hypothesis that formulation or delivery may influence response. Exploratory moderation analyses also suggested age-related variation in neuropathic pain response for RLN97 and RLN98. These findings should be interpreted cautiously given the exploratory nature of the analyses and the number of comparisons performed.

The large sample, randomized double-blind placebo-controlled design, and pragmatic evaluation of multi-botanical formulations under at-home use conditions are important strengths of this trial. Nevertheless, the six-week intervention and reliance on self-reported outcomes and adherence limit interpretation. Participant attrition is another limitation, as well as the use of fixed multi-ingredient formulations which precludes attribution of effects to individual constituents. The heterogeneous study population may limit generalizability to specific pain conditions or alternative formulations and dosing strategies.

### 4.1. Conclusion

This decentralized randomized controlled trial did not demonstrate statistically significant differences between active formulations and placebo on the prespecified primary pain composite or secondary outcomes. Exploratory findings for RLN98 pain-intensity response and age-related variation in treatment response warrant prospective confirmation and leave open the possibility of effects on specific pain measures. All formulations were well tolerated. These findings provide controlled clinical evidence on three multi-botanical formulations and identify specific hypotheses for future study.

## Acknowledgments

The authors thank the study participants.

## Author Contributions

K. White: conceptualization, methodology, data curation, interpretation, writing – original draft, writing – review & editing. J. Tartar: interpretation, writing – review & editing. S. Hewlings: methodology, investigation, supervision (principal investigator), writing – review & editing. M. Roel: formal analysis, data curation, visualization, writing – review & editing. J. Chen: conceptualization, funding acquisition, resources, writing – review & editing. All authors approved the final manuscript and agree to be accountable for the work.

## Data Availability

De-identified participant-level data and the statistical analysis code supporting the findings of this study are available from the corresponding author upon reasonable request, subject to approval by the study sponsor and execution of a data use agreement. The study protocol is registered at ClinicalTrials.gov (NCT07160712).

## Disclosures

This study was conducted by Radicle Science, Inc. and funded by LivingWell Nutraceuticals, the manufacturer of the study products. K. White, S. Hewlings, J. Tartar, M. Roel, and J. Chen are employees of Radicle Science, Inc. The funder had no role in data analysis or interpretation. The authors have no other conflicts of interest to declare.

## Notes

### Clinical Trial

NCT07160712

### Author Declarations

The Sterling Institutional Review Board gave ethical approval for this work (approval number 14361-SHewlings; protocol RADX_P_2403_RLN).

